# A retrospective EEG analysis for quantitative markers of poor neurological outcome post subarachnoid hemorrhage

**DOI:** 10.64898/2026.11.29.26369206

**Authors:** Fizra Khan, Heikki Kiiski, Mirja Tenhunen, Jaakko Långsjö, Jukka Peltola, Marika Ala-Peijari, Annukka Vahtera, Eeva A. Mäkelä, Essi Raatikainen, Anne Kuitunen, Narayan Puthanmadam Subramaniyam

## Abstract

**Objective:** Identification of secondary complications post aneurysmal arachnoid hemorrhage (aSAH) remains one of the major challenges and hinders favorable patient outcomes. Here, we explored distinct quantitative EEG (qEEG) measures that could serve as prognostic markers of poor outcomes in aSAH patients.

**Methods:** We analyzed EEG data (n=60) of aSAH patients admitted in Tampere University Hospital, free from sedatives effect. Nineteen EEG features related to power spectrum, non-linearity and spectral slope were investigated. Support Vector Machine, Random Forest (RF), and Extreme Gradient Boost (XGB) classified Glasgow Outcome Scale - extended scores into good or poor (n = 32, 28) outcome.

**Results:** Low values of alpha delta ratio (ADR), corrected alpha band, mobility, approximate entropy, hurst exponent and spectral slope were associated with poor outcome (p<0.05). High signal complexity and corrected delta power also held the discriminative power for poor outcome. Moreover, XGB attained highest accuracy (0.733) and specificity (0.848) while RF yielded the highest sensitivity (0.652) and area under curve (0.757).

**Conclusion:** Slow waves and increased signal complexity were identified as potential indicators of poor outcome in aSAH.

**Significance:** qEEG markers serve as a promising tool for early prognostic assessment of aSAH allowing timely clinical decisions to improve patient outcomes.

## 1 INTRODUCTION

Aneurysmal subarachnoid hemorrhage (aSAH), a type of stroke caused by aneurysm rupture, globally affects approximately 9 out of 100,000 individuals per annum and varies by region (De Rooij et al., 2007). The prognosis of aSAH is highly affected by secondary brain injury mechanisms (Baldwin et al., 2004; Van Gijn et al., 2007) like delayed cerebral ischemia (DCI) which affects approximately 30% of aSAH patients (Dabus and Nogueira, 2013; Roos, 2000). Cerebral arterial vasospasm, cortical spreading depolarizations, and micro thrombosis plausibly contribute to DCI, causing death or severe disability in the affected patients (Dodd et al., 2021). While nimodipine treatment contributes to risk mitigation and DCI management (Feigin et al., 1998; Veldeman et al., 2016), pathophysiology and prevention of DCI is still not fully understood, which remains critical to curb long-term morbidity and mortality.

Cerebral vasospasm in aSAH can be detected with digital subtraction angiography (DSA), Computed Tomography Angiography (CTA) scans and Transcranial Doppler (TCD). The Modified Fisher scale, which reflects the radiological severity of the primary hemorrhage, has a predictive value for DCI. However, these methods are suboptimal in detecting DCI before irreversible damage occurred due to their static nature, and limited sensitivity and specificity (Kumar et al., 2016; Park et al., 2019). For research purposes, DCI defined by the consensus criteria proposed by (Vergouwen et al., 2010), is widely accepted. In clinical practice, however, DCI diagnosis remains challenging, as clinical deterioration may be caused by DCI mimics such as hydrocephalus, seizures, infections, prolonged or cumulative sedative effects of medications or metabolic dysregulations. These disturbances can be difficult to assess, especially in sedated or poor-grade patients. Moreover, DCI is still only one of the determinants of outcome after aSAH, alongside early brain injury, the severity of the initial hemorrhage, and other neurological and systemic complications (Claassen and Park, 2022). Methods for detecting and predicting neurological deterioration are therefore urgently needed, as they could provide an opportunity to intervene before additional irreversible brain injury develops.

Continuous electroencephalography (cEEG) monitoring has a potential of identifying neurological state of aSAH patients in clinical settings even before the emergence of clinically observable symptoms due to its high temporal resolution (Vespa et al., 1997). cEEG data in clinical monitoring poses a few challenges in its interpretation. For instance, cEEG is susceptible to various artifacts and confounders, while the high dimensionality arising from its multichannel nature further contributes to the obstacles in visual analysis and interpretation. Quantitative EEG (qEEG) measures are one alternative to overcome this challenge and allow a simplified overview of brain activity. Disturbed cerebral perfusion and cortical network disruption in the event of aSAH can affect EEG, and these changes can be quantified (Ahmad et al., 2022). The non-invasive continuous and quantitative EEG monitoring could be beneficial in outcome prediction if accurate markers can be identified.

Advances in machine learning (ML) have made it possible to diagnose or predict the outcome of diseases in clinical settings, including poor outcomes of aSAH. Previous research studies either used simple qEEG metrics such as alpha delta ratio (ADR) and relative alpha variability (RAV) to predict DCI (Zheng et al., 2022) or used clinical features and neuroimaging for prediction of neurological outcome using ML (Mohammadzadeh et al., 2025; Moriya et al., 2025). It remains unclear whether prediction of neurological outcome could benefit from metrics, capturing advanced characteristics of EEG, like spectral dynamics, excitation-inhibition (E/I) balance and non-linearity. Moreover, this study addresses many factors (e.g., sedative medication, patients’ state of arousal and heterogenous outcome definitions) limiting the interpretation of previous studies involving ADR or RAV (Claassen et al., 2004; Gollwitzer et al., 2015; Rathakrishnan et al., 2011; Van Der Harst et al., 2026).

Long-range temporal correlation (LRTC) property of EEG is known to be observed with power-law decay in power-spectrum (Blythe et al., 2014) while signal irregularity, predictability and complexity are reported to differ between normal and pathological EEG (Cecchin et al., 2010; Vijith et al., 2016). These signal properties can be quantified using Hurst exponent, approximate entropy, and Hjorth parameters. Furthermore, cortical neurons maintain homeostasis of the brain which can be destabilized by events such as aSAH and can be captured using EEG derived E/I ratio (Ahmad et al., 2022). These measures have previously been valuable as markers for neurological events like concussion, stroke, epilepsy and traumatic brain injury (Cecchin et al., 2010; Munia et al., 2017; Páscoa Dos Santos and Verschure, 2022; Tewarie et al., 2023; Vijith et al., 2016). Yet, they have not been investigated for outcomes post aSAH which motivates the present study.

The aim of the study is to identify EEG markers of poor neurological outcome after aSAH, with neurological recovery assessed using the Glasgow Outcome Scale Extended (GOSe), a validated outcome scale (Jennett et al., 1981). To this aim, we investigated qEEG features related to power spectrum, spectral slope analysis for E/I balance, and non-linearity of clinical EEG data. In addition to statistical analysis, we implement three different ML models, Support Vector Machine (SVM), Random Forest (RF), and Extreme Gradient Boosting (XGB) to assess the predictive value of features. These models are well-equipped to handle high dimensional data and capture complex, noisy and non-linear correlates, characteristics of EEG, while also having decent generalization capabilities (Biau and Scornet, 2016; Cervantes et al., 2020; Subasi and Ismail Gursoy, 2010; Tiwari and Chaturvedi, 2019).

## 2 MATERIALS AND METHODS

### 2.1 Participants and Study Protocol

An observational cohort study was conducted on 60 patients with subarachnoid hemorrhage at Tampere University Hospital from July 2019 to December 2021. This observational study is a substudy of Delayed Cerebral Ischemia and Coagulation Alterations After Aneurysmal Subarachnoid Hemorrhage trial (ClinicalTrials.gov, NCT03985176) which was approved by the ethics committee of Pirkanmaa (approval no. R18110).

The inclusion criteria were aSAH confirmed by head CT or DSA, age ≥18 years, admission to the intensive care unit (ICU) within 24 h of aSAH symptom onset, and an anticipated treatment duration of at least 120 h at Tampere University Hospital. Because patients with aSAH present to medical care at varying intervals following the primary ictus, only those admitted within 24 h after aSAH were included to ensure that each patient’s pathophysiological stage of the disease was comparable across the cohort. Video-EEG data was recorded for all included patients during their ICU stay. GOSe was used to assess neurological outcome at 3 months, and scores 5–8 was categorized as a good outcome while 1–4 was categorized as a poor outcome.

The exclusion criteria were known pregnancy, use of any long-term anticoagulant or antithrombotic medication (aspirin <150 mg/day excluded), known active malignancy, cirrhotic liver disease, or end-stage renal disease necessitating renal replacement therapy. These exclusion criteria were consistent with those of the overall study protocol and have been previously described in (Raatikainen et al., 2024).

We evaluated 48 h of video-EEG data retrospectively for each patient in this work. During this period, patients were stimulated based on their clinical requirements, which is defined as a systematic evaluation of the level of consciousness of the patient. Different types of stimulation were performed including verbal, tactile, light, and pain stimulation. Annotations were made for stimulations in EEG recordings. 10-min EEG data was extracted after each annotated stimulation. If sedative or antiepileptic medication was administered within 2 h before stimulation, the post-stimulation EEG data was excluded from the analysis due to the potential confounding effects of the medication on EEG results. All extracted 10-min segments for each patient were passed for preprocessing.

### 2.2 EEG Recordings

Continuous video-EEG monitoring was performed using 13 electrodes longitudinal bipolar montage. Disposable, CT compatible cup electrodes (Spes Medica, Italy) were placed according to the International 10-20 system (Fp2, Fp1, T4, T3, F4, F3, C4, C3, P4, P3, O2, O1, Cz). The sampling rate of 500 Hz was used for EEG. Concurrent synchronized video recording was done with NicoletOne EEG-recorder (Natus medical Inc. USA), with software version v5.95.0.25.

### 2.3 Preprocessing

A band pass filter of 0.5 – 40 Hz was applied. Data was further divided into 5 second epochs and z-score-based epoch rejection was applied to each channel. Epochs exceeding 3 standard deviations from median, marking them as artifactual, were removed across all channels to preserve temporal consistency. Independent Component Analysis was used to remove artifactual components like eye blinks/movements, using a frontal channel, and muscle artifacts. Autoreject algorithm was further employed without data interpolation to remove any remaining artifacts from the data. All data was preprocessed using MNE-Python v1.8.0 (Gramfort, 2013; Larson et al., 2024) and Autoreject v0.4.3 (Jas et al., 2017) packages in Python v3.9 and v3.10. Figure 1 illustrates the schematic of the analysis process.

**Figure 1.**
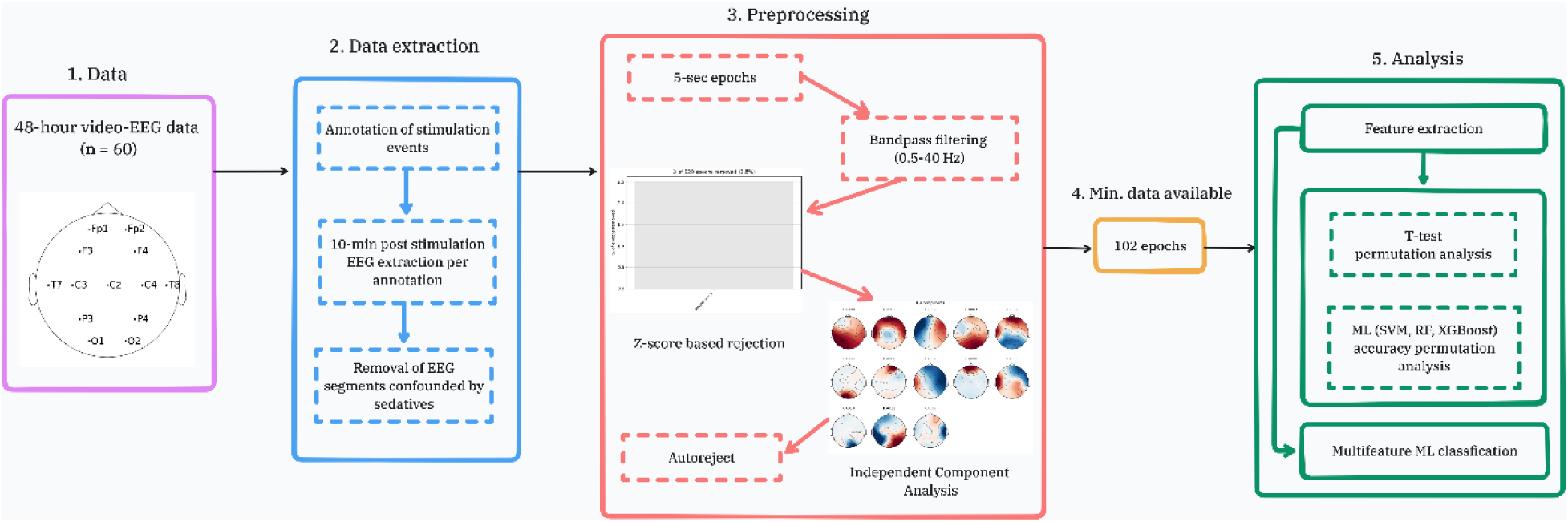
EEG data processing and analysis pipeline. Data was preprocessed across all patients using same steps. The final 102 epochs were retained for all patients based on subject with the lowest artifact free epochs.

### 2.4 Feature Extraction

After preprocessing, the remaining data was used for feature extraction. The chosen number of epochs was 102, based on the subject with the lowest artifact free epochs available. Therefore, features extraction was performed on 102 epochs for each patient. They were extracted for each channel and epoch, subsequently averaged across epochs.

#### 2.4.1 Frequency Domain

The power spectral density (PSD) was extracted using the Welch method and frequency bands delta (0.5 – 4 Hz) theta (4 – 8 Hz), alpha (8 – 13 Hz), beta (13 – 30 Hz) were calculated by adding the absolute power across frequency bands. In addition to canonical frequencies bands, alpha delta ratio (ADR) and relative alpha variability (RAV) were calculated. ADR was extracted by taking the ratio of alpha to delta powers. RAV was calculated using the quantitative method described in (Vespa et al., 1997). First, the ratio between alpha and total power (1-20 Hz) was taken, called relative alpha. Subsequently, the variability was calculated across epochs as described in (1):

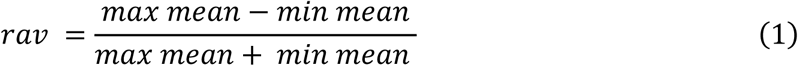

#### 2.4.2 Aperiodic Components

Fitting oscillations and one-over f module (FOOOF, v1.0.0) was used to parameterize aperiodic and periodic components from the EEG to isolate oscillatory behavior (Donoghue et al., 2020). The FOOOF model was fitted on 3–40 Hz, and the aperiodic components were characterized by slope (*X*) and offset (*b*) of the PSD with fixed aperiodic mode. The slope was multiplied by –1 to get the raw slope from the data. FOOOF parameters max peak height was 0.1 while 8 was given as max number of peaks. Mathematically, it is described in (2).

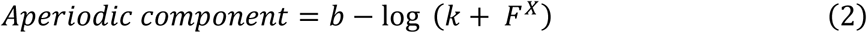

Moreover, corrected spectral features were also computed by removing the aperiodic component from EEG data.

#### 2.4.3 Non-linear features

Hjorth parameters (Hjorth, 1970) are non-linear that include three features: activity, mobility, and complexity calculated in time domain. The equations for each parameter are described in (3), (4) and (5) respectively:

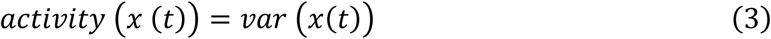

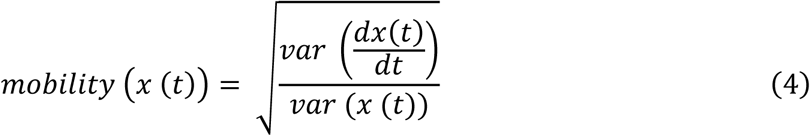

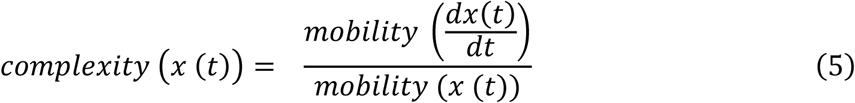

Two additional non-linear parameters such as Approximate Entropy (ApEn) and Hurst Exponent (H) were explored. If the signal is deterministic, ApEn value is low and it indicates that the signal exhibits a trend (Pincus, 1991). While low H values indicate that the signal does not exhibit LRTC property and the samples are far apart from each other (Blythe et al., 2014). ApEn and H were calculated with Python modules Antropy v0.1.9 and Hurst v0.0.5.

### 2.5 Statistical Analysis

The patients were divided into poor and good neurological outcome groups. A permutation t-test (n = 10,000) was performed on the extracted features, with p-values computed using maximum statistics to correct for multiple comparisons. Difference between group means was evaluated for statistical significance. The significance threshold was taken as 0.05 and Cohen’s d was computed for effect size.

### 2.6 Machine Learning Model

For all three models, SVM, RF, and XGB, nested cross validation was employed due to a limited number of samples. Two feature representations were used for prediction: (i) a multifeature vector consisting of all features averaged across channels, and (ii) single-feature vectors computed separately for each electrode–feature combination to determine regional differences. For multifeature classification, metrics such as accuracy, specificity, sensitivity and area under the curve (AUC) were used while for single feature; accuracy was chosen as the evaluation metric. For statistical significance of the observed accuracy, permutation t-test was performed, and p-values were computed with maximum statistics to correct for multiple comparisons with 0.05 as significance level.

## 3 RESULTS

In feature classification, accuracy was observed for classification of neurological outcome of aSAH with the given qEEG feature. Furthermore, the distribution of features across individual GOSe scores is visualized to examine descriptive variation in individual scores.

### 3.1 Cohort Description

The cohort comprised of 60 patients with mean age of 59.1 years (SD ± 14.1 years) and 78.3% were females. The number of patients in the two groups, poor outcome and good outcome, was 28 and 32 respectively, which were acquired based on their GOSe scores. Other baseline characteristics are consistent with the prior observational study and have been described in (Raatikainen et al., 2024).

### 3.2 Spectral Features

In spectral features, shown in Figure 2, only lower ADR in the poor outcome group reached statistical significance across all channels (p < 0.05) with C3 (t_stat_ = 3.74) channel having the highest value and O2 (t_stat_ = 2.89) having the lowest value. There were no statistically significant differences between two groups in frequency band powers of delta, theta, alpha, and beta in any given channel.

**Figure 2.**
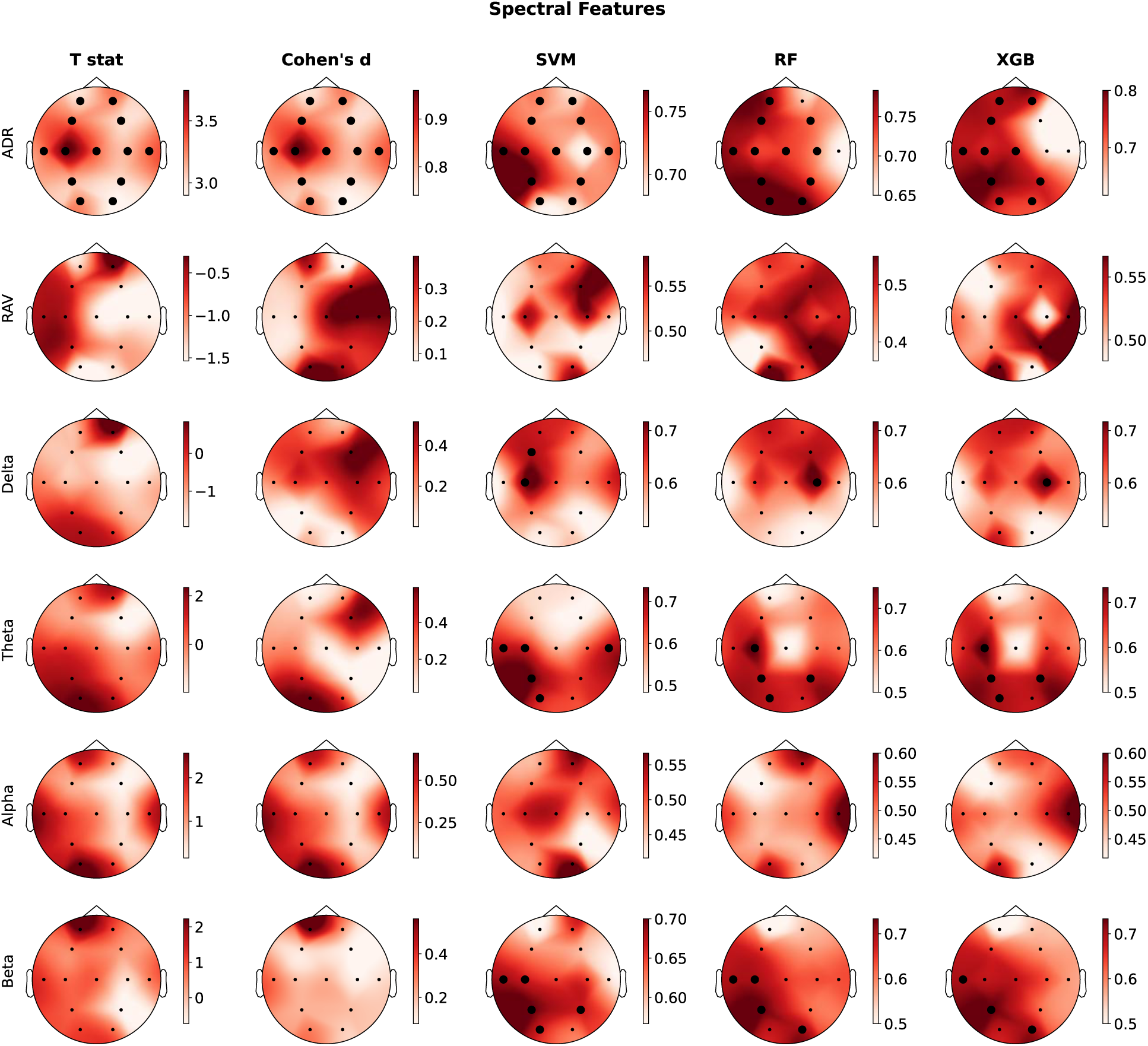
Lower ADR was significant in poor outcome group. The topological graphs show results obtained from statistical and machine learning analysis for uncorrected spectral features. Features are in the rows while columns show t-statistics, Cohen’s d and accuracy of SVM, RF and XGB. The values of statistics and accuracies are indicated by adjacent color bars. Permutation testing for both independent t-statistic and machine learning models were performed and corrected for multiple comparisons using maximum statistics to obtain significance. The small black dots on the topograph represent the location of electrodes. If an electrode is statistically significant (p < 0.05), it is highlighted with big, bold dots.

When focusing on individual GOSe scores descriptively, low ADR and high power in delta frequency in scores 1 and 2 are present while no major differences were found for other features among individual scores (Figure 3).

**Figure 3.**
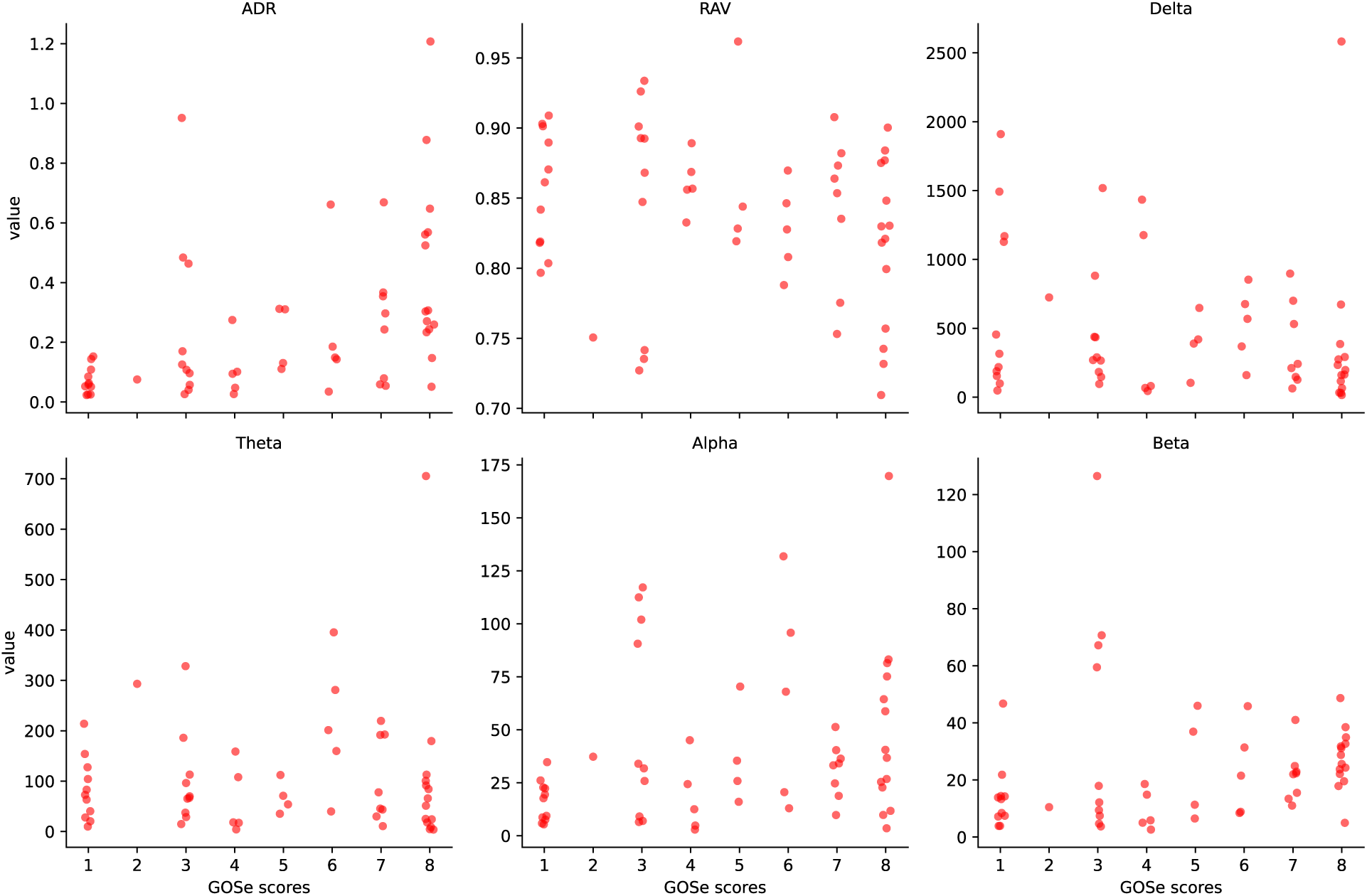
ADR is the lowest for GOSe scores 1 and 2. The graph shows jitter plots for each uncorrected spectral feature. Each data point represents a value averaged over 13-channels for a single subject (n=58). The x-axis denotes GOSe scores (1-8) while the y-axis denotes the feature value. Two data points being outlier, belonging to GOSe score 6 and 1 have been removed from this plot.

Statistically significant classification performance was observed for ADR in SVM, RF, and XGB across channels highlighted in Figure 2. The highest classification accuracy was given by the XGB model in P3 (acc_obs_ = 0.8) electrode. RAV did not show classification performance above chance level in the three models.

Among classification performance obtained by ML models, delta, theta and beta bands showed statistically significant accuracy for classification of neurological outcome in all three models. For delta band, central channels C3 (SVM = 0.716) and C4 (RF, XGB = 0.716) showed significant classification performance. No difference in accuracy among the models was found. For theta band, P3 (SVM = 0.733) and C3 (RF = 0.75, XGB = 0.733) electrodes had the highest accuracy.

Beta band showed the highest accuracy of 0.733 on P3 channel in three models. Alpha band did not show any significant classification performance. The results are illustrated in Figure 2.

### 3.3 Non-linear Features

Other than activity, all non-linear features showed statistically significant differences between two groups across the electrode montage (p < 0.05) (Figure 4). Effect size for permutation t-test among the electrodes was relatively uniform over the electrodes; however, the highest effect size was found in the central electrodes for all significant features. Max Cohen’s d was found to be 1.36 at Cz electrode for complexity.

**Figure 4.**
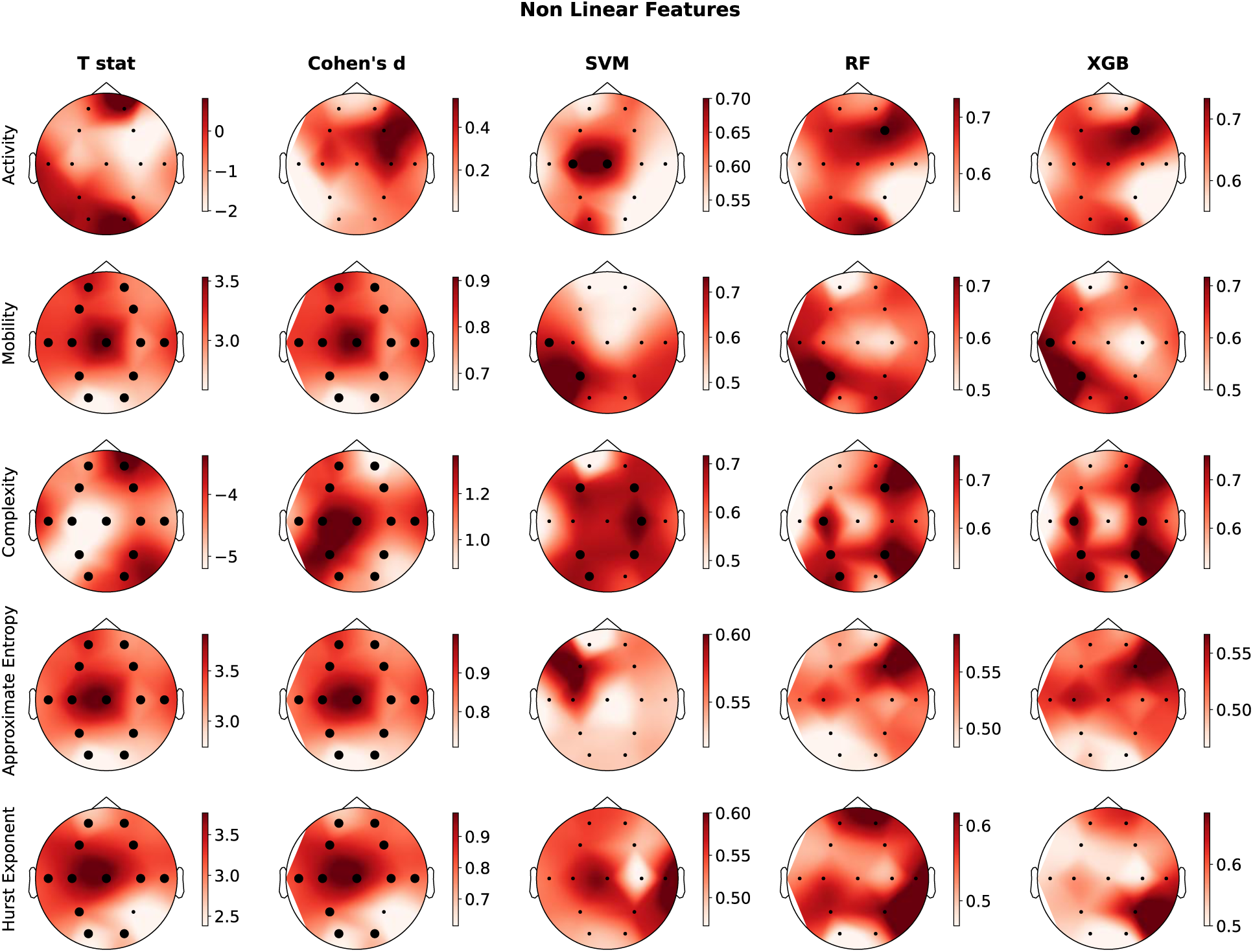
All non-linear features showed statistical significance (except Activity). The topological graphs show results obtained from statistical and machine learning analysis. Other metrics and notations are described in Fig 1.

In addition, Figure 5 depicts low mobility and high complexity for 1‒4 individual GOSe scores descriptively. High ApEn and Hurst Exponent was observable for 5‒8 GOSe scores. However, the spread of the data is found to be limited, indicating low variability.

**Figure 5.**
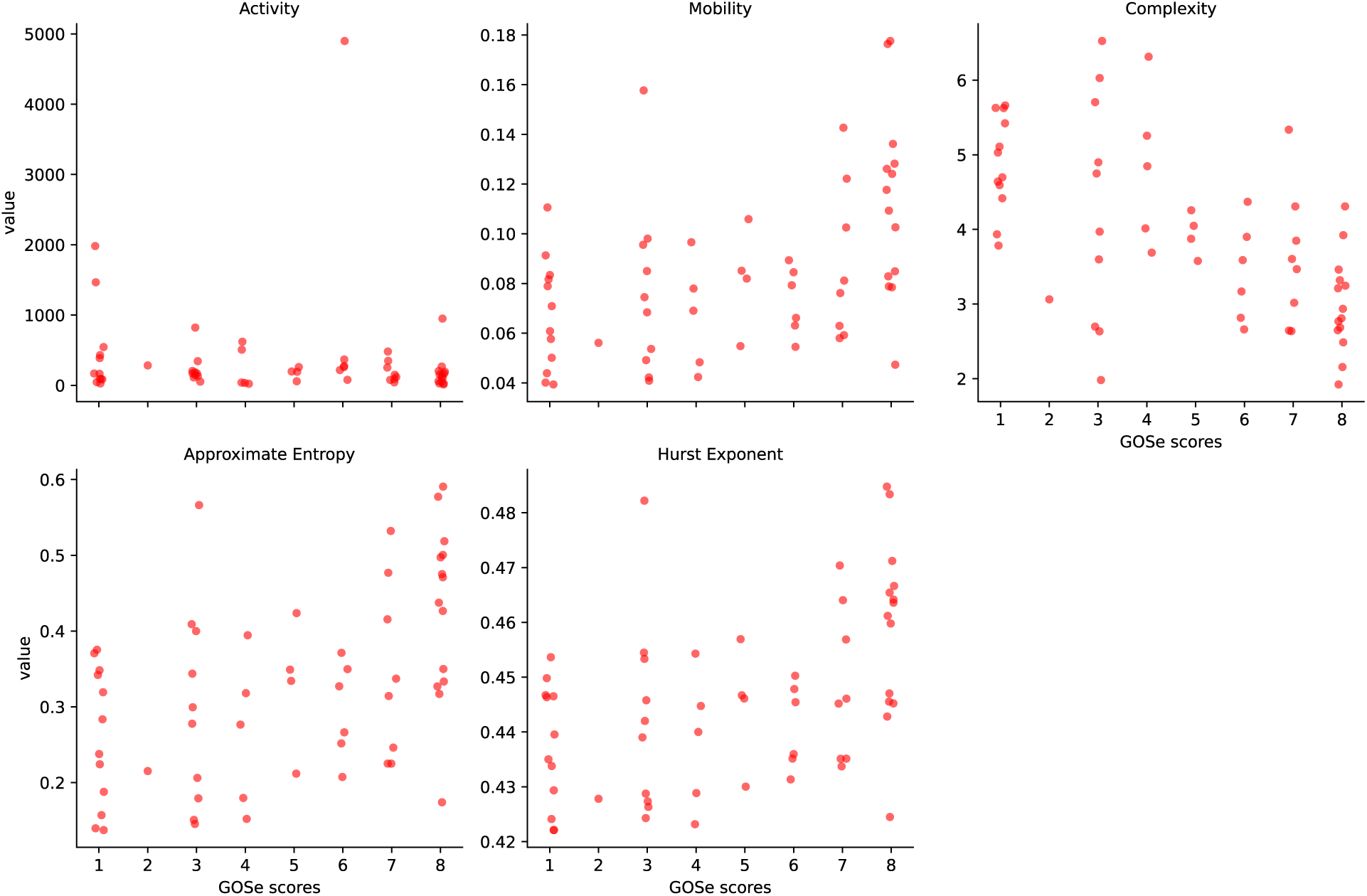
Low mobility and high complexity are observed for GOSe scores 1-4. The graph shows jitter plots for each non-linear feature and each subject (n=60). Other notations for jitter plots are described in Figure 2.

As compared to statistical permutation results, ML models exhibited statistically significant performance in classifying neurological outcomes (Figure 4) for a few electrodes in activity, mobility, and complexity. Electrodes T7 and P3 showed significant performance for activity. In mobility, XGB showed the highest significant classification accuracy of 0.7 and 0.716 in P3 and T7 electrodes respectively. For complexity, parietal and occipital channels were statistically significant for all three models with the highest accuracy in P3 electrode of 0.75 given by RF and XGB.

### 3.4 Corrected Spectral Features

Electrodes highlighted in Figure 6 for corrected low ADR were statistically significant (p<0.05). Low alpha power and high delta were found to be statistically significant (p < 0.05) for poor outcome group as compared to favorable outcome in contrast to uncorrected alpha and delta frequencies. Frontal and central electrodes showed statistically significant results for the spectral slope with a decrease shown in poor outcome group. Corrected RAV, corrected theta band, and spectral offset did not reveal statistical significance.

**Figure 6.**
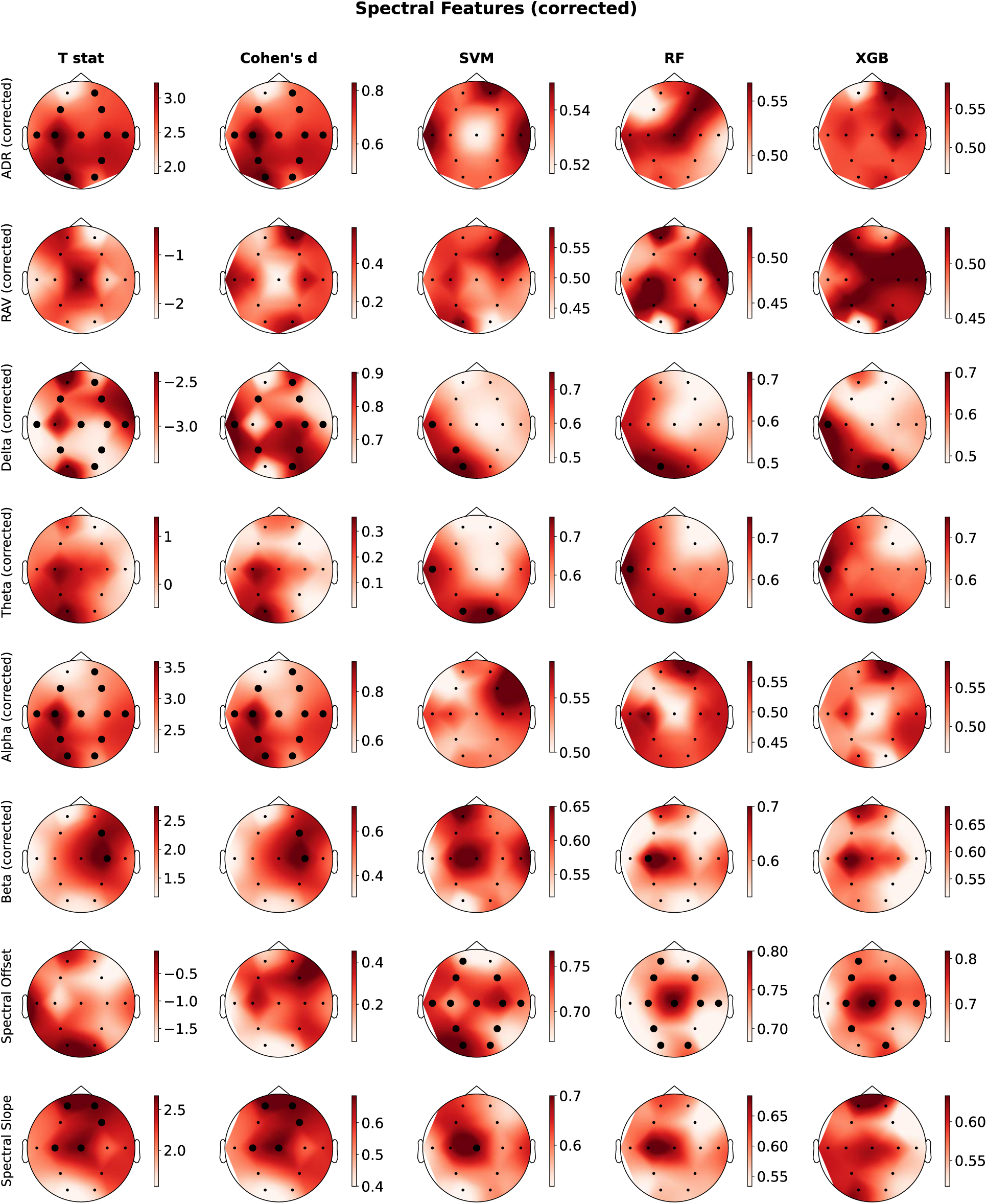
Corrected ADR, delta band, alpha band, and spectral slope showed statistical significance. The bands were corrected by removing the aperiodic component from the power spectra. The topological graphs show results obtained from statistical and machine learning analysis for corrected spectral features. All metrics and notations are described in Fig

When observing the numerical values in each score, low values of corrected ADR and alpha corrected power were observed for low GOSe scores (1–4) while delta power was high. Low spectral offset and high spectral slope can be seen for GOSe score 8 as compared to GOSe score 1. (Figure 7)

**Figure 7.**
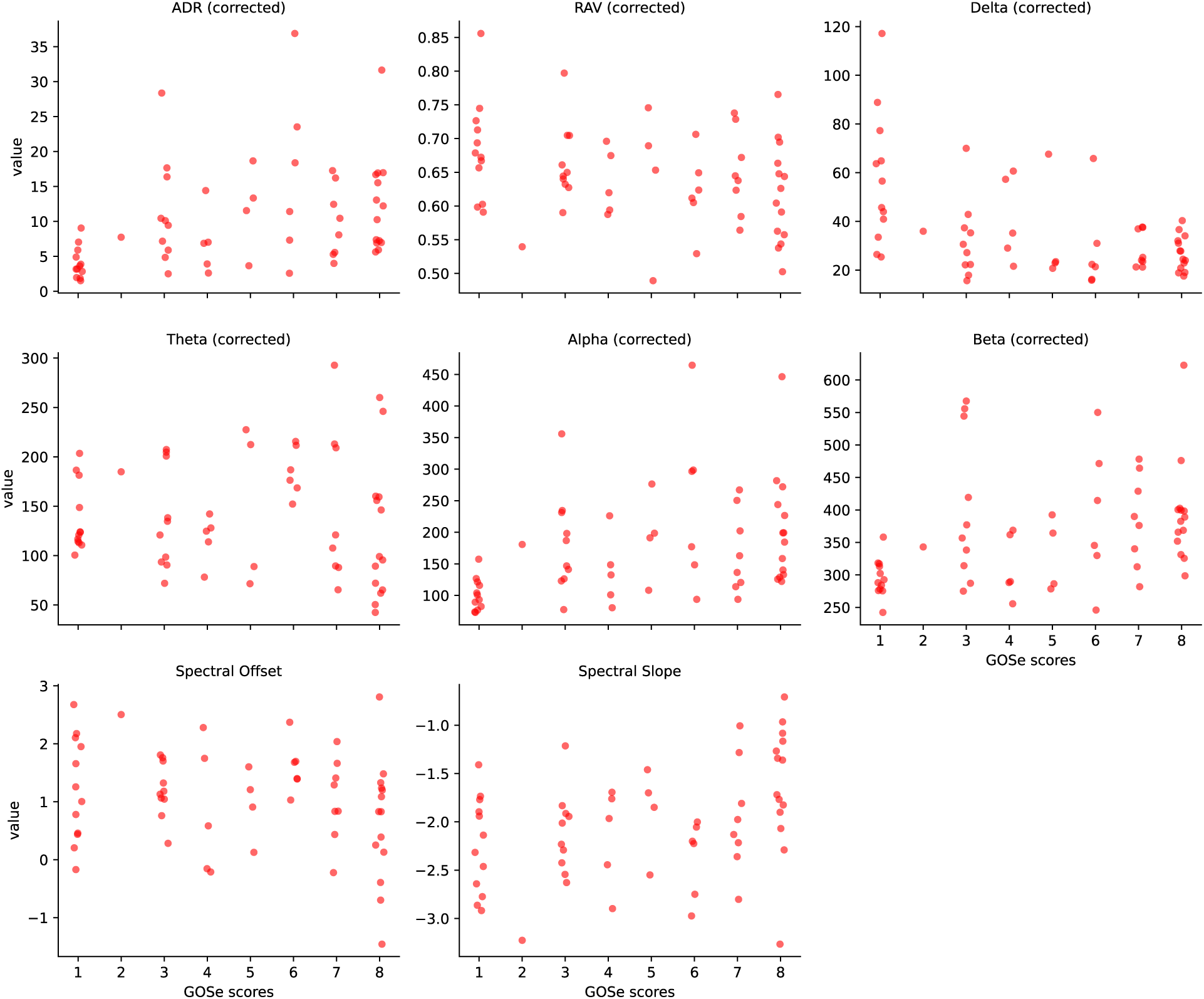
Low spectral offset and high spectral slope for GOSe score 8 when compared to GOSe score 1. The graph shows jitter plots for each non-linear feature and each subject (n=60). Other notations for jitter plots are described in Figure 2. The bands were corrected by removing the aperiodic component from the power spectra.

ML models showed significant classification in spectral offset across all electrodes for SVM, RF, and XGB (Figure 6). The highest classification performance for spectral offset was given by XGB with accuracy 0.816 in Cz electrode while performance by RF was also similar. In delta and theta bands, T7, O1, O2 and P3 showed significant performance with highest accuracy greater than 0.70 in all three models.

### 3.5 Multifeature classification

The performance of ML models, when multi-featured classification was conducted (i.e. all features were used together), is mentioned in Table 1.

**Table 1.** RF shows relatively higher AUC values. No difference in accuracy of the models can be observed. The models classified good or poor neurological outcomes using all features combined as inputs. The table shows the values of each metric obtained from the supervised models.

| **Metrics** | **SVM** | **RF** | **XGB** |
|---|---|---|---|
| Accuracy | 0.700 ± 0.041 | 0.700 ± 0.082 | 0.733 ± 0.024 |
| Sensitivity | 0.578 | 0.652 | 0.611 |
| Specificity | 0.818 | 0.752 | 0.848 |
| AUC | 0.735 | 0.757 | 0.750 |

The results showed that XGB had slightly higher accuracy compared to SVM and RF. While RF showed slightly higher sensitivity, the specificity in XGB was the highest among all three models. Moreover, AUC was consistent across all three models.

## 4 DISCUSSION

In this study, we used several advanced qEEG features to demonstrate their statistical association with neurological outcome following aSAH. We found ADR, corrected alpha and delta frequencies, spectral slope and other non-linear features to be linked with poor neurological outcome. The multi-featured ML classification revealed moderate accuracy and AUC across SVM, RF and XGB classification models. Our analysis was restricted to EEG recorded after clinical stimulation and free of recent sedative or antiepileptic medication. This reduced pharmacological confounding and standardized the arousal state at the time of recording, so that the EEG reflected each patient’s best achievable level of responsiveness, another novel aspect of this work.

In studies (Rosenthal et al., 2018; Rots et al., 2016; Vespa et al., 1997; Xu et al., 2025; Yu et al., 2019), lower ADR and RAV values were associated with patients who developed DCI or vasospasms. The pooled sensitivity and specificity were 0.83 and 0.74 respectively for ADR in the reported studies. In our results, ADR was consistently found to be low in poor neurological outcome group across the electrode montage with high effect size which aligns with the current literature. This suggests that ADR remains a robust indicator of poor outcome in aSAH patients.

There are several differences between above-mentioned studies and the present study. Firstly, this study uses sedative free and post-stimulation data when compared with most of the previous studies. Secondly, most previous qEEG studies in aSAH have focused on detecting DCI or vasospasm, whereas fewer have examined functional outcome, typically using mRS or GOS and conventional spectral measures such as alpha power (Gollwitzer et al., 2019). Our study extends this work by relating a broader set of qEEG features, including aperiodic and non-linear measures, to 3-month functional recovery assessed with more extensive GOSe.

While inspecting band frequencies corrected for aperiodic components, delta and alpha frequencies showed statistical significance. Delta band was found to be higher in poor outcome group while alpha band was lower. These findings are consistent with previous reports linking increased delta and reduced alpha activity to DCI (Rosenthal et al., 2018) and to poor functional outcome after aSAH (Gollwitzer et al., 2019).

The uncorrected delta and alpha bands did not show any statistical significance against their corrected counterparts. This observation is consistent with recent work demonstrating that broadband aperiodic activity can influence conventional spectral estimates and thereby affect the interpretation of oscillatory band power (Brake et al., 2024). Spectral slope was also found to be low in the poor outcome group. The slope is considered an indirect measure for excitation and inhibition balance in neuronal activity and appears to be steeper in our analysis. This may be suggestive of neuronal inhibition activity owing to neuronal injury. However, the physiological interpretation of these aperiodic components is still an active area of research and consequently warrants cautious assessment. Moreover, ML models did not perform adequately on these features in single feature analysis.

We also found that non-linear features were statistically significant with poor outcome group eliciting high complexity and low mobility, while ApEn and Hurst exponent were lower in this group. The observed combination of lower ApEn and lower Hurst Exponent in this study reflects differences in the underlying temporal dynamics within this cohort. However, the relationship between these measures is difficult to interpret as they can be influenced by factors pertaining to data length and parameter selection, affecting their reliability. Furthermore, mobility shows the rate of change of a signal and complexity quantify the differences in the temporal dynamics relative to a simple waveform. Low mobility and high complexity in the poor outcome group indicate the presence of wave dynamics that are slow varying but complex.

Another interesting finding of this study is the disagreement in results between statistical approach and machine learning approach. For instance, the spectral offset shows significant accuracy given by ML models but not by statistical permutation test. This may be explained with the fact that statistical tests find results by grouping the data and ML treats each sample individually. We can infer that there is high interindividual variability characterized by spectral offset reflecting differences in neuronal firing for each subject. In contrast, low corrected ADR shows significance in group level statistics showing the global effect and reiterating the role of aperiodic components, as opposed to ML models. Moreover, RF and XGB performed equally better as compared to SVM in all the significant features.

Furthermore, spectral features were prominent in central and temporal channels, nonlinear dynamics were prominent in central and parietal channels while corrected spectral features were prominent in frontal and central with slow waves dominating all channels. This suggests that these brain regions correspond to brain dynamics described by the respective features. It is also found that lesions in anterior cerebral artery and middle cerebral artery are more likely to result in unfavorable outcome of aSAH (Veldeman et al., 2024) indicating that our features might hold further anatomical information and combining with other modalities, can be useful in clinical settings.

In multi-featured classification, XGB demonstrated relatively better accuracy and specificity as compared to SVM and RF. However, no substantial differences were found between their overall performances. When compared with single feature classification, we can see that some features do not hold any useful information which can affect the results when all the features are pooled together. In ML studies (Megjhani et al., 2020; Shu et al., 2024; Zhang et al., 2023), where these models are applied to demographic, hematology, clinical and imaging data, the accuracy was found to be between 0.74 and 0.796 and AUC between 0.749 and 0.867 with RF having the highest AUC value. Our results from both single features and multi-featured classification support these levels, with XGB having the highest accuracy in both cases. This emphasizes that the highlighted qEEG features may be useful for outcome prediction of aSAH, alongside other clinical features, reflecting their potential utility in clinical settings and guiding interventions. However, these findings are exploratory and require further validation.

Our study has a few limitations. Firstly, the EEG data obtained from patients in a clinical setting are affected by a wide range of artifacts. Despite the use of established artifact removal procedures, it is possible that residual artifacts persisted in the data. Another limitation is the small number of channels used which can lower the resolution of EEG data. Additionally, the number of sample points may not be sufficient for machine learning predictions as these models require hundreds or thousands of training samples to provide reliable predictions.

## 5 CONCLUSION

In summary, we explored several new qEEG features in addition to traditional ADR and RAV which can identify the risk of poor outcomes in aSAH patients. EEG data included in our study was free of any confounded sedatives. ADR and slow waves remained the main markers of unfavorable outcome. Differences between groups in Hjorth parameters, complexity and mobility, were statistically significant suggesting complex brain dynamics following aSAH. Aperiodic components such as the spectral offset and spectral slope showed interindividual variability and hinted toward high neuronal inhibition activity, respectively. Our work demonstrates the potential in advance EEG features for risk identification in aSAH patients.

## 6 ACKNOWLEDGEMENTS

This work was supported by the Research Council of Finland (Flagship of Advanced Mathematics for Sensing Imaging and Modelling, grant 359185), Tampere University strategic profiling in health data science funded by the Research Council of Finland (2021-2026) and Faculty of Medicine and Health Technology’s eye and neuroscience bequest funding from Tampere University.

## 7 CONTRIBUTORS

**Fizra Khan:** Conceptualization, Data Curation, Formal Analysis, Methodology, Visualization, Writing – Original Draft, Writing – Review and Editing

**Heikki Kiiski:** Conceptualization, Data Curation, Investigation (patient recruitment, data collection), Writing – Original Draft, Writing – Review and Editing

**Mirja Tenhunen:** Investigation (data collection), Writing – Review and Editing **Jaakko Långsjö:** Investigation (patient recruitment), Writing – Review and Editing **Marika Ala-Peijari:** Investigation (patient recruitment), Writing – Review and Editing

**Annukka Vahtera:** Investigation (patient recruitment), Writing – Review and Editing

**Eeva A. Mäkelä:** Investigation (data collection), Writing – Review and Editing

**Essi Raatikainen:** Investigation (patient recruitment), Writing – Review and Editing **Anne Kuitunen:** Investigation (patient recruitment), Writing – Review and Editing **Jukka Peltola:** Conceptualization, Writing – Review and Editing

**Narayan Puthanmadam Subramaniyam:** Conceptualization, Formal Analysis, Funding Acquisition, Methodology, Writing – Original Draft, Writing – Review and Editing

## Data Availability

All data produced in the present study are available upon reasonable request to the authors.

